# Prospective In-silico Simulation of the LATIFY Trial Using Biomedical Knowledge Graph and Real-World Data–Driven AI Modeling

**DOI:** 10.64898/2026.12.10.26370125

**Authors:** Amichai Perlman, Maayan Shoshan Hazan, Hadas Neuman, Marina Goldman, Tamir Raveh, Amina Alskarov, Michael Shapiro, Eran Barash, Eden Tordjman, Flavio Dormont, Francisco Beca, Omri Matalon

**Author notes:** Corresponding author: Omri Matalon, QuantHealth Ltd., Derech Begin 132, Tel Aviv, Israel. Corresponding author.

## Abstract

**Background:** Reliable prediction of phase III oncology trial outcomes remains an unmet need, and prospective validation of in-silico trial simulation is limited. LATIFY evaluated ceralasertib plus durvalumab versus docetaxel in patients with advanced or metastatic NSCLC whose disease had progressed after anti-PD-(L)1 therapy and platinum-based chemotherapy. We prospectively assessed whether a prespecified, real-world data-driven simulation could predict the trial’s overall survival (OS) and progression-free survival (PFS) results before public disclosure.

**Methods:** We developed a semi-mechanistic AI simulation model that integrates patient-level clinical histories with biologically informed drug representations to model OS and PFS. The model’s patient-level outcome prediction performance was evaluated against a hold-out set of real-world patients. The model’s trial level prediction performance was evaluated against past randomized NSCLC studies. The LATIFY trial was then simulated prospectively using the trial’s prespecified eligibility criteria and endpoint definitions, before trial readout and without access to interim or unpublished results. Virtual comparator and investigational cohorts were generated to estimate survival curves, hazard ratios, 95% confidence intervals, p-values, and median survival.

**Results:** Patient-level predictive performance of survival demonstrated sustained discrimination across follow-up, with time-dependent ROC-AUC values ranging between 0.74 and 0.8 across time bins. At the trial level, simulated and observed outcomes were concordant. Across 16 pairwise comparisons from 14 NSCLC trials, the model predicted statistically significant treatment benefit with an F1 score of 0.86 and accuracy of 0.94 for OS, and an F1 score of 0.82 and accuracy of 0.81 for PFS.

The prospective LATIFY simulation was completed before trial readout using a virtual cohort of patients based on RWD patients meeting eligibility criteria. For OS, the simulation predicted no significant treatment effect. The predicted hazard ratio was 0.91 (95% CI, 0.74-1.12; p=0.38), and median OS was 10.7 months for docetaxel and 12.8 months for ceralasertib plus durvalumab. The subsequently reported trial result was closely aligned, with an observed hazard ratio of 0.90 (95% CI, 0.75-1.09; p=0.287) and median OS of 10.0 and 11.1 months, respectively. For PFS, the simulation predicted no significant treatment effect. The predicted hazard ratio was 1.07 (95% CI, 0.85–1.33; p=0.58), and the median PFS was 3.8 months (95% CI, 3.4-4.2) for docetaxel and 4 months (95% CI, 3.6-4.4) for ceralasertib plus durvalumab. The observed PFS similarly showed no significant difference between treatment and control with a hazard ratio of 0.87 (95% CI, 0.73-1.04; p=0.133), and median PFS of 4.1 months in both arms. Both analyses indicated no statistically significant OS or PFS benefit.

**Conclusions:** In a fully prospective setting, the prespecified in-silico simulation correctly predicted that LATIFY would fail to demonstrate statistically significant improvements in either OS or PFS. This prospective prediction of phase III trial failure before public readout highlights the potential of in-silico simulation to strengthen go/no-go decision-making, improve portfolio prioritization, and reduce the clinical, financial, and operational costs of advancing unlikely-to-succeed oncology programs.

## Introduction

Late-stage failure is the central inefficiency of oncology drug development. Only 3-7% of cancer drugs entering phase 1 reach FDA approval, with a large portion of attrition occuring in phase 3.^1–3^ A single failed phase III program consumes years, large patient cohorts and substantial capital, with median capitalized development costs per approved drug estimated near $1 billion once failures are included.^4^

A major reason is that early-phase evidence systematically overstates benefit. Phase II treatment effect estimates are inflated by selection, because only promising results proceed to phase III, and by design: oncology phase II studies are often single-arm and judged against historical controls, which inflates false-positive error rates^5^. As a result, response-based signals are frequently larger in phase II than in subsequent phase III trials.^5–9^ This overestimation has been shown in early-phase estimates for PD-(L)1 agents as well.^10^ The problem is sharpest for immuno-oncology combinations, which have often advanced without predictive biomarkers or optimized designs,^11^ and several, including tiragolumab and bempegaldesleukin, failed phase 3 after promising non-pivotal phase 2 results.

NSCLC after progression on anti-PD-(L)1 therapy and platinum-based chemotherapy illustrates this pattern. Docetaxel remains the standard comparator, and recent randomized trials of novel agents against it, such as CONTACT-01, EVOKE-01, SAPPHIRE, and TROPION-Lung01 did not show a significant survival benefit.^12–15^ LATIFY (NCT05450692) tested ceralasertib, an ATR kinase inhibitor, with durvalumab against docetaxel in this setting.^16^ The rationale came from the non-randomized phase 2 HUDSON study, in which durvalumab plus ceralasertib showed an ORR of 13.9% and a median OS of 17.4 months, clearly better than the other HUDSON combinations.^16,17^ Whether this efficacy signal would translate into a survival benefit over docetaxel remained uncertain, providing a suitable test case for prospective, independent quantitative prediction ahead of the phase III readout.

A number of approaches aim to inform such decisions before readout. Mechanistic QSP models have previously been used to predict phase III oncology outcomes before disclosure, including the FLAURA2 and MARIPOSA trials in EGFR-mutated NSCLC^18^. They require extensive disease- and drug-specific parameterization, and the published NSCLC model addresses PFS rather than overall survival (OS). Target trial emulation uses observational data to approximate a randomized comparison,^19,20^ however this requires the treatment contrast to be observed in routine care, which is rarely true for novel regimens. Machine-learning models trained on registry data predict whether a trial will meet its primary endpoint,^21,22^ however they rely on trial-level features. They are therefore restricted to designs resembling past trials and cannot capture patient-level variability or the potential impact of specific patient characteristics on trial outcome.

These approaches share a limitation: few have been tested prospectively, with predictions fixed before the result was known. Retrospective reconstruction of known trials is open to model-selection and confirmation bias. The few published prospective predictions to date have relied mainly on mechanistic models of targeted therapy in biomarker-defined populations, leaving open whether a patient-level approach driven by real-world data can predict the outcome of a randomized immunotherapy combination trial in an unselected, previously treated population. Here we report such a test. Before the LATIFY results were disclosed, we deposited time-stamped predictions of overall and progression-free survival for ceralasertib plus durvalumab versus docetaxel,^23^ and we compare them with the trial results.

## Methods

### Modeling Framework

#### Conceptual Overview

The QuantHealth modeling framework uses a semi-mechanistic clinical trial simulation approach to predict population-level outcomes for randomized clinical trials. The framework uses models trained on real-world longitudinal patient-level data, including both data-driven outcome modeling and biologically informed representations of therapeutic agents and disease processes. It allows empirical accuracy and mechanistic generalization in oncology trials without relying on fully specified mechanistic models of cancer pathophysiology. This framework has been used successfully to simulate trials in several therapeutic areas, including cardiovascular disease^24^ and ulcerative colitis^25^.

The framework uses large-scale observational data to identify associations between patient traits, treatment exposures, and outcomes over time, observed across different populations. Structured biological priors are integrated through knowledge graph embeddings encoding associations between drugs, molecular targets, pathways, and NSCLC cancer biology. This hybrid structure advances the model beyond pure observational emulation, imparting a latent mechanistic architecture without needing complex systems-level equations.

Models simulate patient-level time-to-event estimates, characterizing individualized risk trajectories for NSCLC oncology outcomes. These models combine baseline demographic and clinical metrics, longitudinal health narratives, and treatment allocations. Drug exposure is represented through multidimensional embeddings sourced from a biomedical knowledge graph, defining a therapy’s relationships to biological and physiological pathways in oncology.

This framework delivers two essential capabilities: (i) precise modeling of real-world clinical heterogeneity and endpoint dynamics in line with Clinical Trial Emulation principles, and (ii) generalization capability for unseen drugs within the same biologically informed latent space. Therefore, the framework can simulate, predict, and optimize clinical trials under both observed and new therapeutic conditions, bridging empirical outcome modeling and mechanistic insights.

### Data Sources & Ethics

#### Data Sources and Standardization

The development of the simulation models leveraged two complementary real-world data repositories: longitudinal health claims data from PurpleLab and electronic health record (EHR) data sourced from OMNY Health, both anonymized and linked by DataVant. PurpleLab’s database captures adjudicated medical and pharmacy claims from diverse payers, while the OMNY Health EHR network compiles structured clinical data from multiple health systems across the United States. Datasets used for training the simulation models covered the timeframe from 2014 to 2024.

The datasets contain detailed patient information including diagnoses, procedures, medication exposures, and demographics. Claims data provides insights into healthcare utilization, whereas EHR data contributes clinical details such as laboratory results and physiology readings. These data were standardized using the Observational Medical Outcomes Partnership (OMOP) Common Data Model, ensuring consistency across clinical terms, temporal sequences, and longitudinal patient histories. Standardized OMOP terminologies were used to harmonize conditions, drug exposures, procedures, and outcomes, leading to replicable cohort definitions and feature construction.

A comprehensive drug-centric knowledge graph, comprising approximately 150,000 biomedical entities and over 7 million relationships across compounds, genes, proteins, diseases, pathways, and pharmacological traits, was used. This knowledge graph curates and processes data from over 30 open-source and licensed databases (such as DrugBank, ChEMBL, UniProt, Reactome, etc.) and is further enriched through semi-automated content extraction and expert curation, including drug mechanisms, molecular targets, and pathways. These relationships are used to formulate drug-level representations (embeddings), including mechanistic and pharmacological homologies across therapies. A detailed description of the knowlege graph has been published.^26^ The integration of these representations with longitudinal patient data empowers the simulation framework to incorporate biologically informed structure, allowing generalization to unobserved drugs and contexts.

#### Construction of Longitudinal Patient Histories

For every patient, longitudinal health histories were formulated as sequences of clinical events in chronological order, commencing prior to cohort inclusion and continuing through follow-up. Baseline covariates included demographic features, advanced or metastatic NSCLC risk factors, co-existing conditions, previous oncological events, and baseline therapies at cohort initiation. Covariate trajectories were summarized within defined windows, allowing the model to identify associations between dynamic patient contexts and outcome risks.

#### Outcome Definition and Follow-up

Overall survival was defined as the time from the index date to death from any cause. Death is recorded in the PurpleLab database from curated mortality sources, including the Death Index, the Social Security Index, and obituaries. Patients without an observed event were censored at the end of available follow-up.

Disease progression is not reliably captured in structured real-world data^27^. To support progression-related trial simulations, we therefore derived a pragmatic progression proxy from the model’s predicted patient-level survival trajectories. This choice was informed by the observed association between progression-free survival (PFS) and OS in NSCLC, including patient-level associations and correlations between treatment effects across some trial settings^28,29^. The proxy was used to generate simulated progression-related outcomes; it should not be interpreted as directly observed radiographic progression or as an independently validated prediction of RECIST-defined PFS. For more details see appendix (“Supplementary Methods S1”).

#### Ethics

This study used retrospective, de-identified patient-level data with no direct patient identifiers available to the researchers. As a retrospective analysis of de-identified data, the study received a determination of exemption from WCG IRB under 45 CFR § 46.104(d)(4) and was conducted in accordance with relevant guidelines and regulations. The simulated trial, LATIFY, is registered at ClinicalTrials.gov (NCT05450692); the authors did not conduct or have access to the trial.

### Outcome Modeling Strategy

#### ClinBoost Framework for NSCLC Oncology Time-to-event Modeling

NSCLC oncology outcomes were modeled using the ClinBoost framework, a patient-specific survival modeling methodology designed to appraise the time to initial event from a designated index date. Each patient received an index date marking trial entry, with the outcome label indicating both event occurrence and the respective time to event or censoring, enabling accurate handling of censored data.

Patient representation incorporates structured clinical histories prior to index and recent treatment exposures. Historical features are aggregated within predefined time frames preceding indexation, while treatment is encoded based on unique drugs administered within a fixed pre-index period.

ClinBoost uses an ensemble architecture that integrates gradient-boosted trees with time-partitioned logistic regression layers to compute event probabilities over multiple temporal intervals. These interval predictions are transformed into personalized survival curves, providing foundations for cumulative incidence estimations and subsequent trial simulations.

#### Prevention of Information Leakage and Post-hoc Calibration

Stringent measures were instituted to prevent information leakage from the LATIFY trial during model creation or simulation. No LATIFY data, including interim analyses, outcomes, or unpublished results were incorporated for model training, parameter tuning, or validation. All model components, feature definitions, and analytical strategies were predetermined before simulation.

In primary analysis, no post-hoc recalibration was implemented post-trial result disclosure. Model performance assessment relied solely on the comparison of predefined simulation outputs with published trial results, ensuring that observed congruence reflected prospective predictive precision rather than retrospective alignment.

### Trial Emulation and Aggregation

#### Virtual Trial Construction and Randomization

To emulate the LATIFY trial, eligible patients were chosen from real-world data using prespecified criteria consistent with clinical protocol. A virtual trial cohort was developed to match the target population, with patient outcomes simulated under both the experimental and control arms.

In accordance with the trial protocol, the simulation cohort consisted of patients with advanced or metastatic NSCLC qualifying for second- or third-line therapy after progression on anti-PD-(L)1 and platinum doublet treatments.

Exclusion criteria were applied to exclude patients with NSCLC and SCLC mixed histology, previous malignancies treated within five years, severe ongoing therapy toxicities, active autoimmune disorders, inappropriate number of prior lines of therapy, and those with previous ATR inhibitor exposure.

#### Generation of Simulated Trial Outcomes

Patient-level predicted event-risk trajectories were collated in each arm. At each time point, each patient’s modeled survival probability was averaged across all eligible patients, giving an arm-level mean survival curve (the complement of the cumulative incidence curve) with no censoring. The curves are presented in the standard Kaplan–Meier format used for NSCLC oncology trials, up to 18 months of follow-up. They allow qualitative and quantitative assessment of risk accumulation and therapeutic impact over time.

#### Estimation of Treatment Effects and Statistical Inference

The simulation framework generates patient-level survival probabilities over time rather than discrete event times, precluding the direct application of conventional time-to-event analyses such as Cox proportional hazards regression and the log-rank test. Arm-level survival curves were obtained by averaging patient-level survival probabilities, with pointwise 95% confidence intervals calculated using Agresti–Coull limits based on the planned trial sample size. Median survival and corresponding confidence limits were estimated by interpolation of the mean survival curve and its confidence bounds. The hazard ratio (HR) was approximated as the ratio of cumulative hazards (negative log survival) between treatment arms at the prespecified follow-up horizon of 18 months, with the corresponding 95% confidence interval and p-value derived using the delta method (see Supplementary Methods S2). This measure summarizes the relative cumulative hazard over the specified follow-up period and approximates the Cox HR under proportional hazards, although the two estimates may diverge when treatment effects vary over time. All prospective simulation estimates were generated according to a predefined analysis plan without post hoc modification. Statistical significance was evaluated in the context of concordance with the observed trial results rather than as independent evidence of treatment efficacy.

Following publication of the LATIFY results, a post hoc analysis was conducted using the same model-predicted patient-level survival probabilities within a Monte Carlo framework that generated discrete event times and enabled conventional survival analyses. This analysis was designed to assess the sensitivity of the model-derived treatment effect estimates and statistical conclusions to the choice of statistical methodology.

### Model Performance Evaluation

#### Validation Across NSCLC Oncology Outcomes Trials

Performance of the NSCLC oncology outcomes model was evaluated both at the patient and trial levels, characterizing model robustness over diverse trial types, therapeutic approaches, and baseline risk profiles.

At the patient level, model performance was assessed with real-world longitudinal clinical data, reflecting the data-generating processes used during model development. Data segments were randomly divided into training (80%), validation (10%), and test (10%) cohorts at the patient level for independent evaluation. Time-to-event predictions employed ROC-AUC metrics calculated over distinct intervals, offering an understanding of temporal predictive performance.

At the trial level, hypothetical trial outcomes were compared with published randomized trial findings. The reference set for this evaluation (Supplementary Table S1) encompassed trials yielding both statistically significant and neutral outcomes, enabling evaluation across an effect size spectrum and therapeutic settings.

Model accuracy was assessed by examining concordance between simulated and observed hazard ratios, reinforcing the model’s ability to represent relative treatment effects at a population scale. These analyses gauged prediction success by the extent to which simulated hazard ratios accurately forecast investigational drug efficacy compared to comparators, specifically when the confidence interval’s upper bound for hazard ratios was below one.

### Post Hoc Monte Carlo Simulation of PFS

After the LATIFY results were published, we ran a post hoc Monte Carlo analysis to evaluate the sensitivity of the prospective PFS hazard ratio to the statistical estimation method. This analysis was not part of the predefined analysis plan. The model-predicted patient-level PFS probabilities were used unchanged to generate individual progression times across repeated virtual trials. In each realization, 297 patients per arm, matching the 594 patients enrolled in LATIFY, were sampled from the eligible virtual population and allocated 1:1.

Event times were generated from each patient’s treatment-specific predicted survival curve, and the simulation incorporated staggered enrollment, loss to follow-up, progression assessment at scheduled visits, and administrative censoring. Each simulated trial was analyzed with Kaplan–Meier estimation, Cox proportional hazards regression and the log-rank test, and results are summarized across 5,000 realizations. Because the patient-level predictions were not changed, differences from the prospective estimates reflect the hazard ratio estimator and trial-conduct features alone. Details are provided in Supplementary Methods S3.

## Results

### Summary of model validation

Model training and patient-level performance were evaluated using a real-world longitudinal dataset comprising 149,432 patients. The dataset was randomly partitioned at the patient level into training (80%), validation (10%), and held-out test (10%) sets to support independent evaluation. Performance was assessed on the held-out test set using time-dependent ROC-AUC metrics computed across discrete time bins spanning up to approximately three years of follow-up.

The OS model showed patient-level discrimination across follow-up horizons, with ROC-AUC values ranging between 0.8 at ≤30 days gradually declining to 0.74 at ≤1132 days (Figure 2).

**Figure 1:**
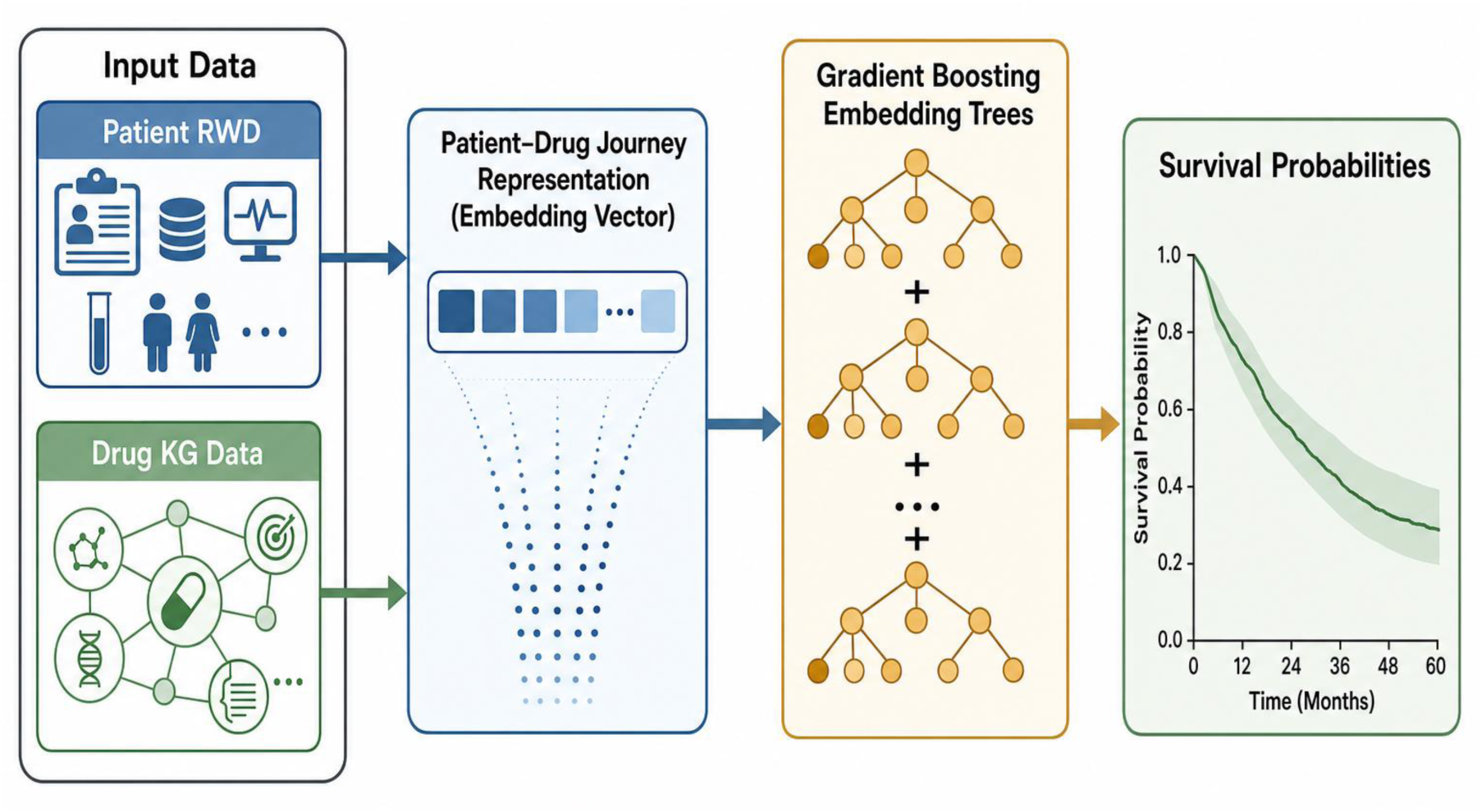
Predictive model architecture and workflow. The predictive model was trained using data from a bio-pharmacological database structured as a knowledge graph and longitudinal real-world clinical data from a linked claims/electronic health records (EHR) database. The knowledge graph captures relationships between biomedical entities (drugs, genes, diseases, side effects, pathways), while the patient-level data includes clinical features, treatment histories, and NSCLC outcomes. Deep entity representations derived from the knowledge graph are combined with patient-drug journey embeddings into a gradient-boosted tree model to predict individual patient-level time-to-event outcomes (survival, adverse events). The simulation begins with cohort construction using eligibility criteria matched to the LATIFY (NCT05450692) protocol. Patient-drug response embeddings and knowledge graph representations are combined in the ClinBoost prediction model, which generates survival probability curves for each simulated patient. Outcomes are aggregated at the trial level to produce simulated hazard ratios, event-free rates, and subgroup-level treatment effects.

**Figure 2.**
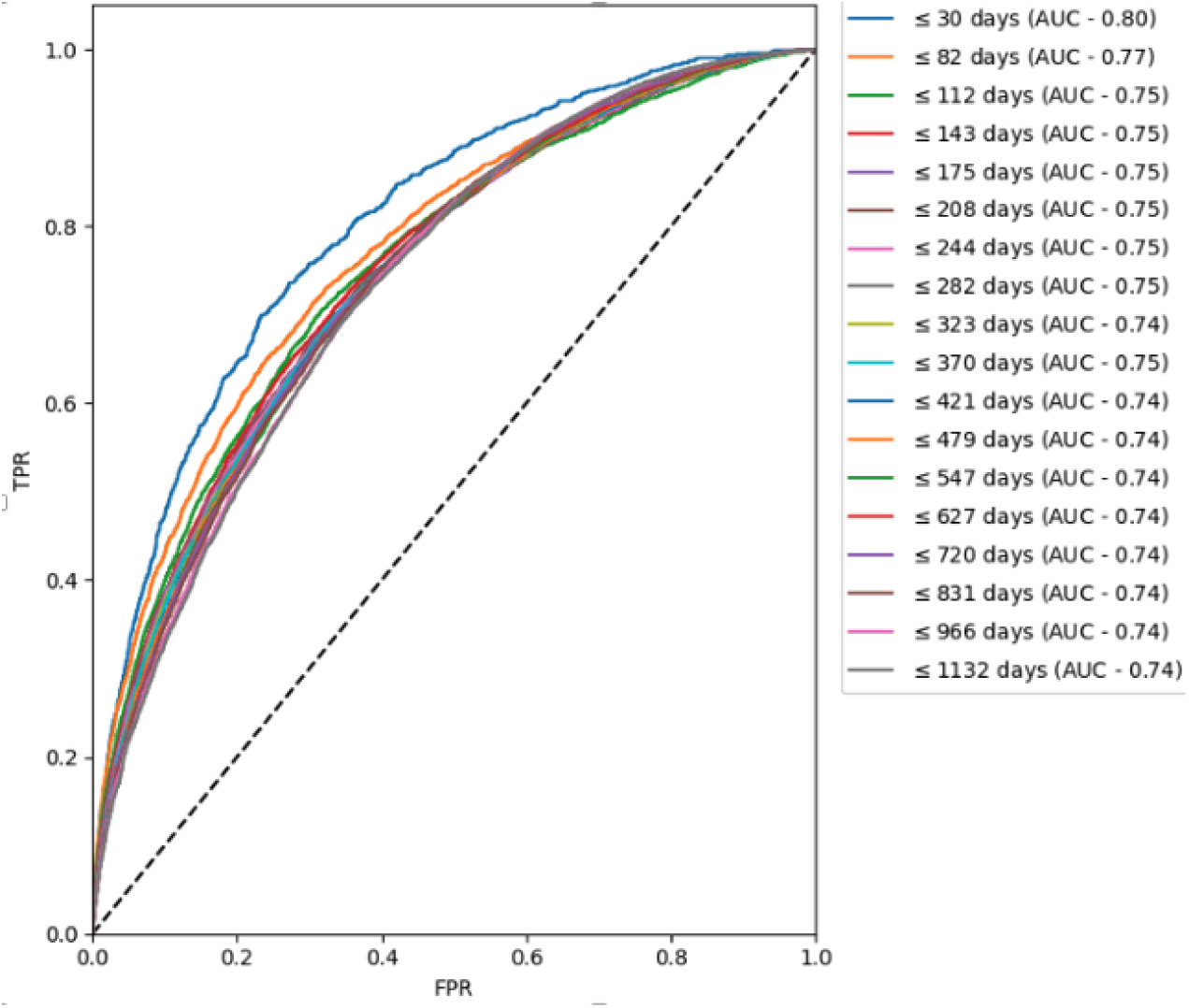
Patient-level discrimination of the overall survival model across follow-up horizons. Receiver operating characteristic curves show discrimination for survival outcomes at the time horizons listed in the legend. The area under the curve (AUC) was 0.80 at ≤30 days and 0.74 at the longest horizon shown (≤1132 days). The dashed diagonal represents chance-level discrimination.

Trial-level validation was then performed against 14 NSCLC trials with 16 pairwise comparisons, spanning multiple therapeutic classes and mechanisms of action, including TROP2-directed antibody-drug conjugate (ADC), Anti PD-L1, DNA cross-linker, IL-1β inhibitor, Microtubule stabilizer, Microtubule inhibitor, and other cardiometabolic agents.

Across the reference NSCLC trials, the model distinguished comparisons showing a statistically significant treatment benefit (HR <1 & p<0.05) from those that did not, with higher overall classification accuracy for OS than PFS (Table 1). For OS, accuracy was 0.94 and the F1 score was 0.857, while for PFS, accuracy was 0.813 and the F1 score was 0.824 (table 1).

**Table 1:** Performance of simulation models in correctly predicting success of OS and PFS across reference trials.

| **Metric** | **OS** | **PFS** |
|---|---|---|
| **Accuracy** | 0.94 | 0.81 |
| **F1 score** | 0.86 | 0.82 |
| **Sensitivity** | 0.75 | 0.88 |
| **Specificity** | 1 | 0.75 |
| **Positive predictive value** | 1 | 0.78 |
| **Negative predictive value** | 0.92 | 0.86 |

**Table 2:**
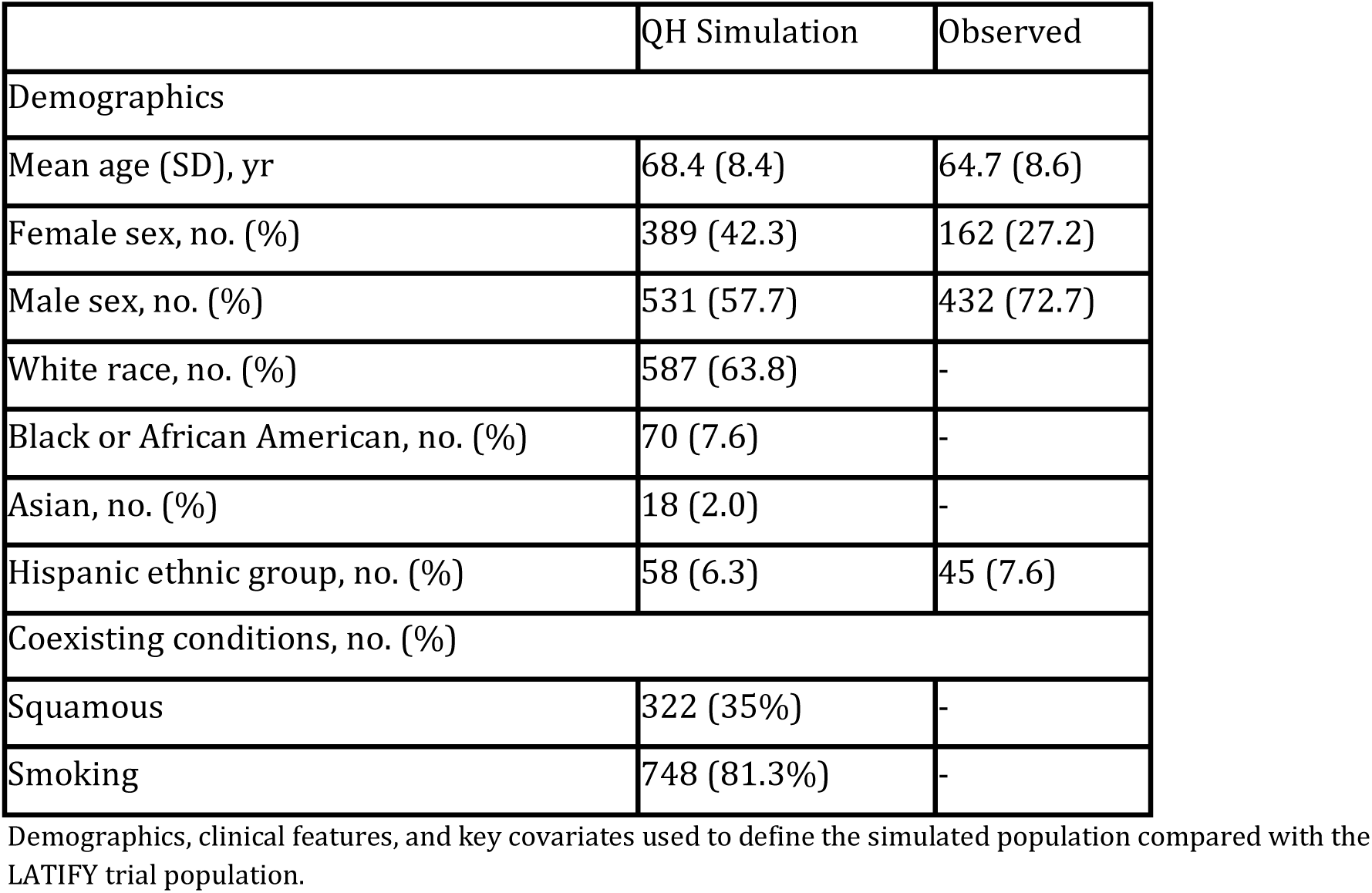
Simulation cohort, baseline characteristics.

|  | QH Simulation | Observed |
|---|---|---|
| Demographics |  |  |
| Mean age (SD), yr | 68.4 (8.4) | 64.7 (8.6) |
| Female sex, no. (%) | 389 (42.3) | 162 (27.2) |
| Male sex, no. (%) | 531 (57.7) | 432 (72.7) |
| White race, no. (%) | 587 (63.8) | - |
| Black or African American, no. (%) | 70 (7.6) | - |
| Asian, no. (%) | 18 (2.0) | - |
| Hispanic ethnic group, no. (%) | 58 (6.3) | 45 (7.6) |
| Coexisting conditions, no. (%) |  |  |
| Squamous | 322 (35%) | - |
| Smoking | 748 (81.3%) | - |

Demographics, clinical features, and key covariates used to define the simulated population compared with the LATIFY trial population.

Across 16 trial comparisons per endpoint, simulated hazard ratios tracked observed treatment effects for both progression-free survival (PFS) and overall survival (OS; Figure 3). For PFS, Pearson and Spearman correlations were 0.74 and 0.77, respectively, with a mean squared error (MSE) of 0.038. For OS, the corresponding correlations were 0.70 and 0.69, with an MSE of 0.015. Thus, PFS showed stronger correlation across comparisons, while OS had smaller absolute prediction errors. Together, these results indicate that the framework captured variation in treatment effects across trials.

**Figure 3.**
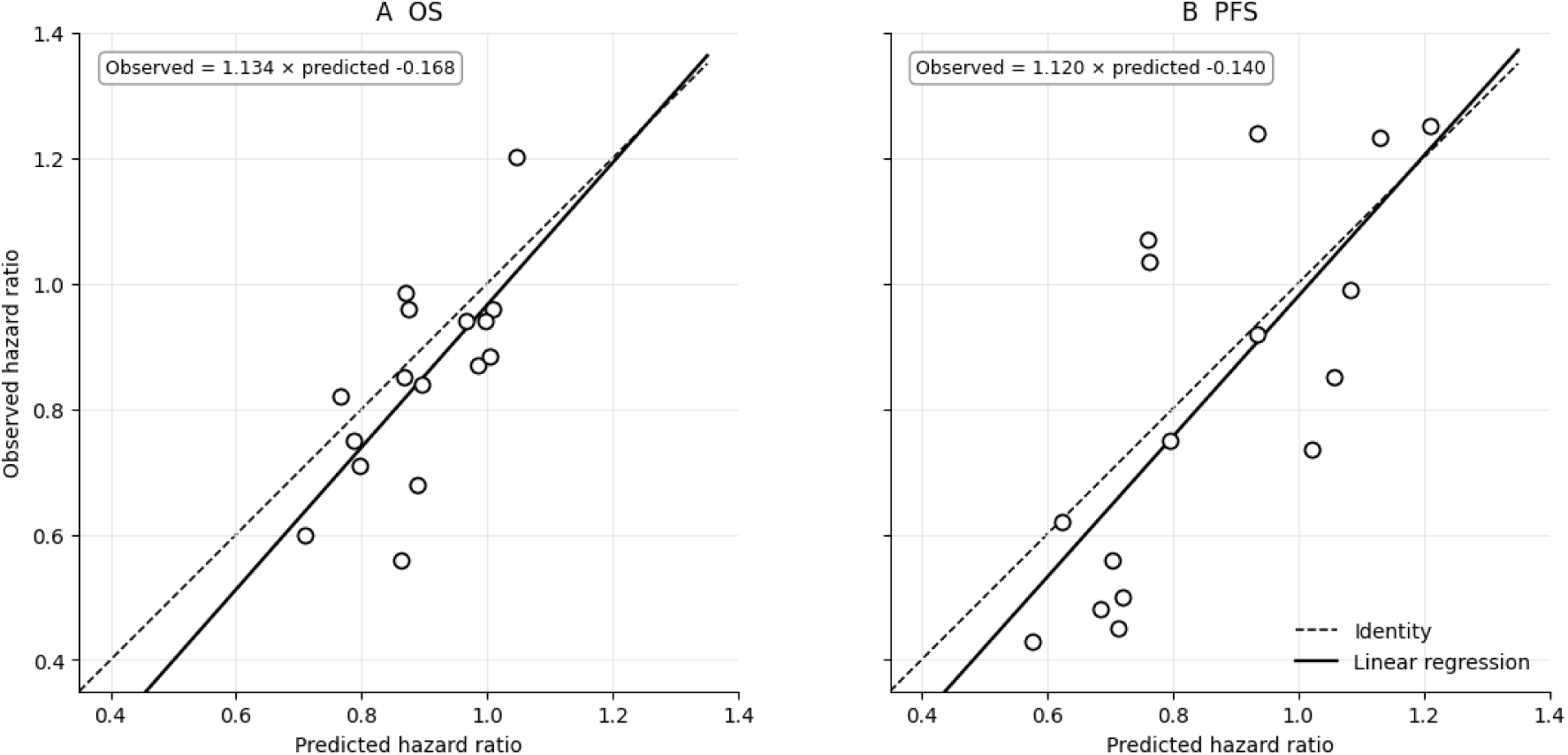
Predicted versus observed hazard ratios for overall survival and progression-free survival. Each point represents one trial comparison for (A) overall survival (OS) or (B) progression-free survival (PFS), with 16 comparisons per endpoint. Dashed lines indicate perfect agreement (observed = predicted); solid lines show ordinary-least-squares regression. The fitted equation is shown in each panel.

### Prospective simulation of LATIFY

The QuantHealth simulation of LATIFY was conducted prior to public disclosure of trial results, and deposited on the Open Science Framework on 11 August 2025 and have not been modified since^23^. The simulation was completed without access to interim analyses or unpublished outcome data. Eligibility criteria were aligned with the target-trial protocol, and the primary simulated endpoints were PFS and OS, consistent with the trial’s primary efficacy endpoints. Model outputs were generated at prespecified follow-up horizons to reflect intermediate and longer-term readouts. The prospective simulations were compared with observed trial outcomes, and agreement was assessed using both relative treatment effects and arm-level median overall survival.

#### Simulation cohort

The eligible cohort comprised 920 patients, with a mean age of 68.4 years (SD 8.4), most of whom were male (531, 57.7%).

The simulation model was trained on a combination of patient-level, real-world clinical data and a drug-centric knowledge graph and validated for patient-level and trial-level performance. The model was then used to simulate LATIFY before public disclosure of trial results, using a locked model and prespecified eligibility criteria and endpoints aligned with the clinical protocol. Patient-level time-to-event models were used to generate virtual trial arms, from which cumulative incidence curves, hazard ratios, confidence intervals, and p-values for outcome were estimated assuming 297 patients per arm. Model performance was interpreted in the context of prior validation across multiple NSCLC outcomes trials.

#### Simulation results

The prospective LATIFY simulation covered up to 18 months of follow-up. Table 3 compares the simulated and observed results.

**Table 3:** Observed vs simulated trial results, quantitative comparison.

|  | **QH prospective simulation** | **LATIFY observed results** |
|---|---|---|
| **Progression free survival** |  |  |
| HR (95% CI) | 1.07 (0.85, 1.33) | 0.87 (0.73, 1.04) |
| P value | p=0.58 | p=0.133 |
| Comparator median survival, months (95% CI) | 3.8 (3.4, 4.2) | 4.1 |
| Investigational median survival, months (95% CI) | 4 (3.6, 4.4) | 4.1 |
| **Overall survival** |  |  |
| HR (95% CI) | 0.91 (0.74, 1.12) | 0.90 (0.75, 1.09) |
| P value | 0.38 | 0.287 |
| Comparator median survival, months (95% CI) | 10.7 (8.9, 12.8) | 10.0 |
| Investigational median survival, months (95% CI) | 12.8 (10.8, 15.6) | 11.1 |

The simulation predicted no statistically significant PFS benefit for ceralasertib plus durvalumab over docetaxel. The simulated PFS curves were closely aligned, with a median PFS of 4 months (95% CI, 3.6–4.4) for ceralasertib plus durvalumab and 3.8 months (95% CI, 3.4–4.2) for docetaxel. The hazard ratio was 1.07 (95% CI, 0.85–1.33; p=0.58), close to the null. The prospectively generated survival curves overlapped closely in both arms, with slightly higher survival in the combination arm during the first 8–9 months and slightly lower survival thereafter (Figure 4).

**Figure 4:**
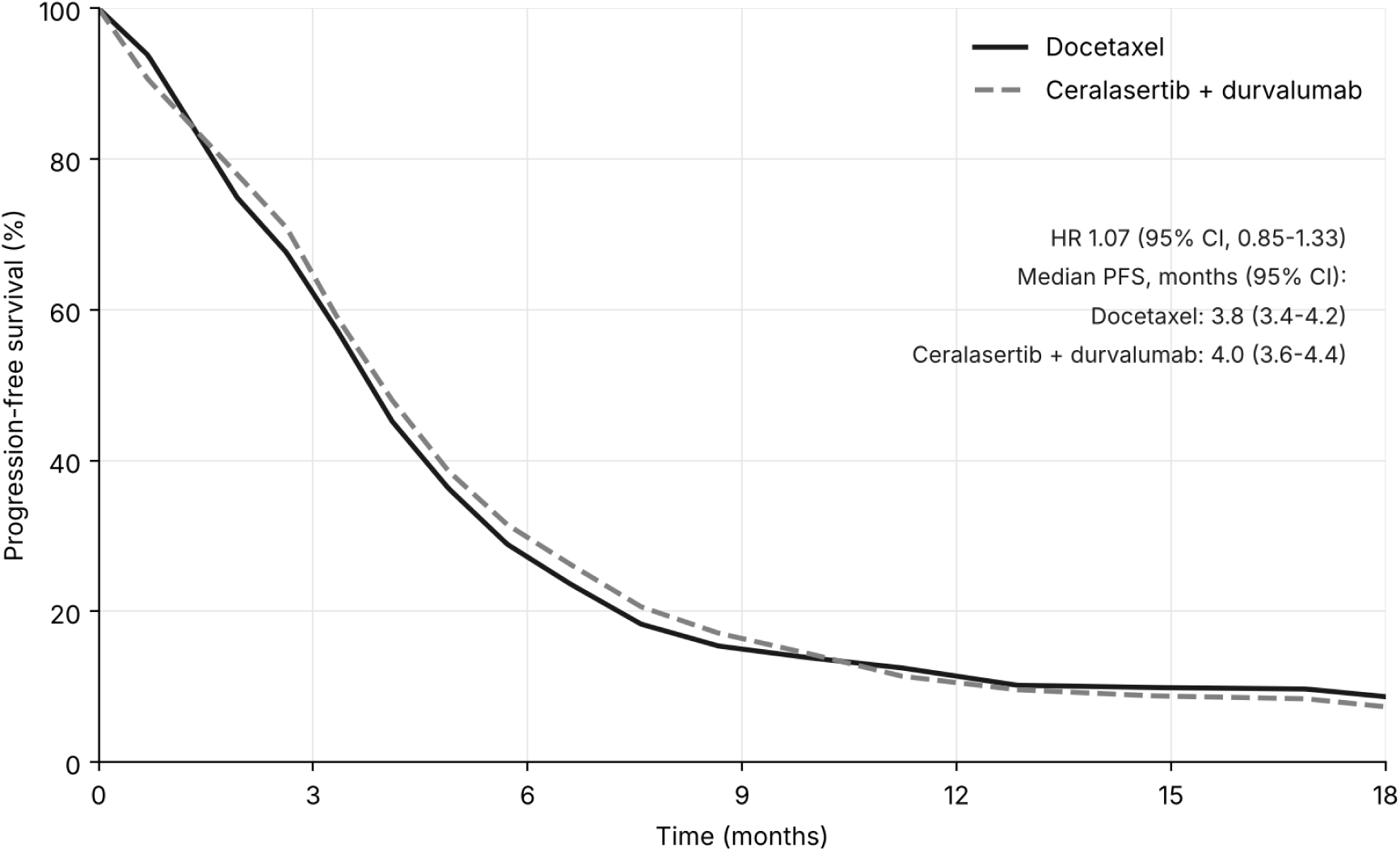
Prospective simulation of LATIFY PFS over time. Simulated cumulative outcome incidence for comparator and investigational arms, with median survival per arm and hazard ratio.

The simulation predicted a small numerical OS benefit for ceralasertib plus durvalumab that was not statistically significant. The simulated survival curves stayed separated in favor of the investigational arm, with a median OS of 12.8 months (95% CI, 10.8–15.6) versus 10.7 months (95% CI, 8.9–12.8) for docetaxel. The hazard ratio was 0.91 (95% CI, 0.74–1.12; p=0.38), and its confidence interval included 1. The prospectively generated survival curves began separating after the first few weeks demonstrating higher survival in the combination arm across follow-up (Figure 5).

**Figure 5:**
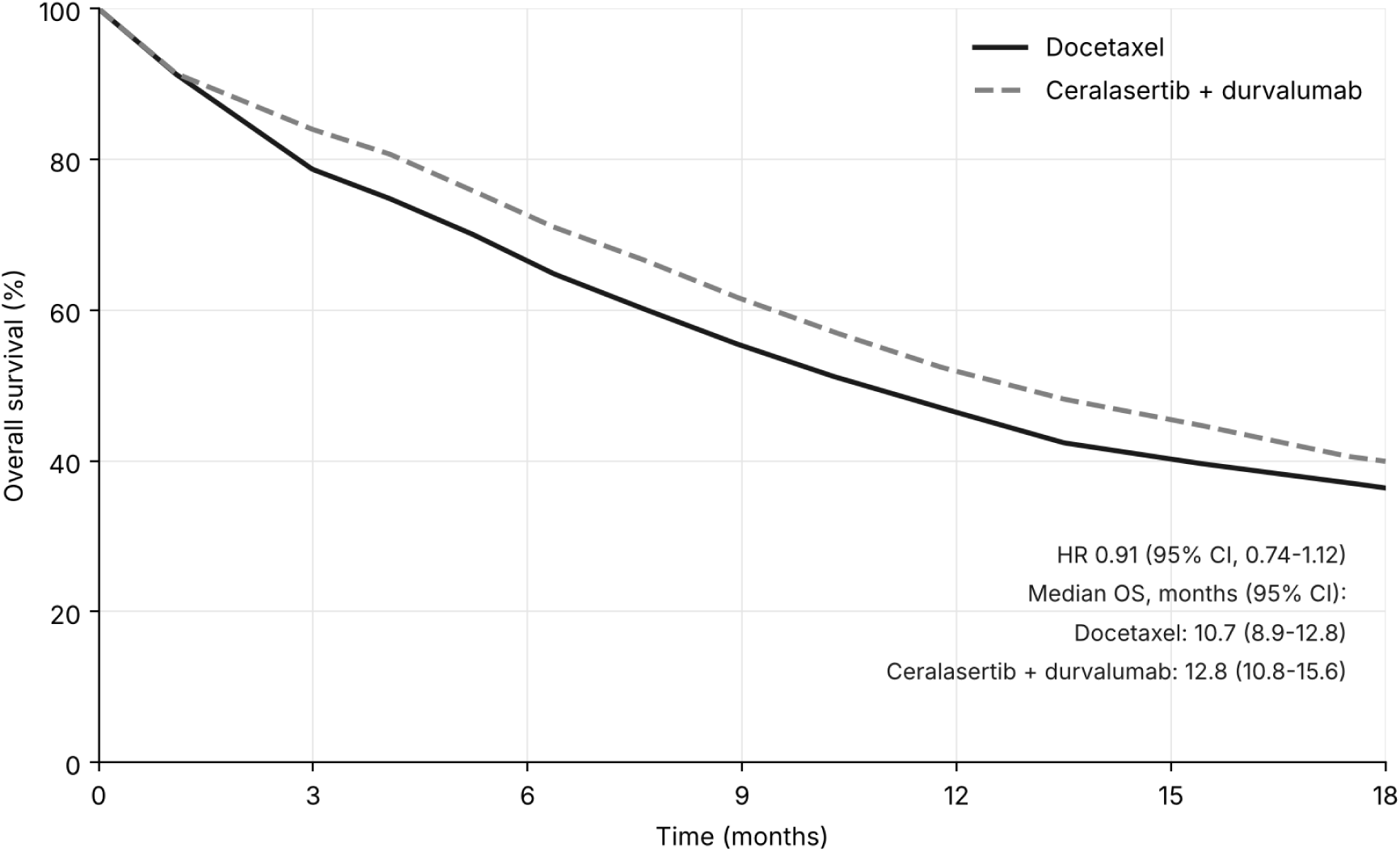
Prospective simulation of LATIFY OS over time. Simulated cumulative outcome incidence for comparator and investigational arms, with median survival per arm and hazard ratio.

#### Comparison with observed trial results

LATIFY was reported as negative on 22 December 2025, when the primary endpoint was announced as not met.^30^ Detailed results were subsequently presented at ELCC in April 2026.^31^ Table 3 presents a summary of prospectively simulated trial outcomes, and that observed upon readout.

For OS, the observed hazard ratio was 0.90 (95% CI, 0.75–1.09; p=0.287), almost identical to the simulated 0.91. The simulation therefore reproduced the direction and magnitude of the relative treatment effect, and the two confidence intervals overlapped almost completely. The observed median OS was 10 months for docetaxel and 11.1 months for ceralasertib plus durvalumab. Both values fell within the simulated confidence intervals, although the simulated medians were higher by 0.7 and 1.7 months, respectively.

For PFS, the observed hazard ratio was 0.87 (95% CI, 0.73–1.04; p=0.133), with a median of 4.1 months in both arms. The simulated medians differed from these by 0.3 months for docetaxel and 0.1 months for ceralasertib plus durvalumab, and the observed value fell within the simulated confidence interval in both arms. The simulated and observed PFS hazard ratios differed by 0.20 and lay on opposite sides of the null. Both indicated a small, non-significant effect, and their confidence intervals overlapped substantially.

Overall, the simulation correctly anticipated that LATIFY would show no statistically significant benefit for either endpoint. It reproduced the observed PFS medians closely and captured the OS hazard ratio more accurately than the PFS hazard ratio.

### Post hoc simulation of PFS using Monte-Carlo framework

Though the prospectively simulated and observed median PFS were close (3.8 versus 4.1 months for docetaxel and 4.0 versus 4.1 months for the combination) and the simulation agreed with the observed null effect, the hazard ratios differed numerically by 0.20 and lay on opposite sides of the null (1.07 simulated versus 0.87 observed). The prospectively generated curves overlapped closely in both arms, with slightly higher survival in the combination arm during the first 8–9 months and slightly lower survival thereafter. Under this time-varying pattern, the fixed-horizon hazard ratio used in the prospective simulation, based on cumulative hazards at 18 months, is expected to differ from the Cox estimate, which weights the hazard across the whole follow-up.

To test this, we generated event times from the same patient-level predictions under trial-like conditions (1:1 allocation of 297 patients per arm, enrollment of 32 patients per month, 5% loss to follow-up per year, and progression assessed every 2 months). Across 5,000 simulated trials, the mean Cox hazard ratio for PFS was 0.95 (95% simulation interval 0.77– 1.16). This reduced the difference from the observed hazard ratio from 0.20 to 0.08, and moved the estimate to a value whose interval includes the observed 0.87. Median PFS was 5.0 months (95% interval 4.3–5.8) for the combination and 4.6 months (4.2–5.6) for docetaxel. These medians are higher than the prospective simulation values, as the Monte Carlo simulation allowed progression events to be “detected” only at scheduled bi-monthly assessments.

## Discussion

This study evaluates a machine learning–driven in silico trial simulation framework through patient-level predictive validation, retrospective trial-level benchmarking across NSCLC studies, and a fully prospective application to the phase III LATIFY trial. At the patient level, the model showed discrimination across follow-up horizons in 149,432 patients, with time-dependent ROC-AUC values between 0.74 and 0.80. At the trial level, validation across 14 NSCLC trials (16 comparisons) showed good concordance between simulated and observed outcomes, with an accuracy of 0.94 and an F1 score of 0.86 for OS, and an accuracy of 0.81 and an F1 score of 0.82 for PFS.

Building on this validation, the prospective simulation of LATIFY, conducted before public disclosure of the trial results, correctly anticipated that ceralasertib plus durvalumab would not produce a statistically significant improvement over docetaxel in either overall survival or progression-free survival. For overall survival, the simulated hazard ratio of 0.91 (95% CI 0.74–1.12) was nearly identical to the observed 0.90 (95% CI 0.75–1.09), and the confidence intervals overlapped almost completely. Together, these findings provide empirical support that a real-world data–driven, semi-mechanistic framework can generate trial-level forecasts for oncology programs before readout, including forecasts of a negative result.

### Concordance across endpoints and measures of effect

The degree of agreement was not uniform across endpoints, which is itself informative. Overall survival, the endpoint on which the model was trained, showed the closest agreement in relative effect. Absolute survival was slightly less precisely calibrated: simulated medians were higher than the observed medians by 0.7 months for docetaxel (10.7 versus 10.0) and 1.7 months for the combination (12.8 versus 11.1), although both observed values fell within the simulated confidence intervals. The upward shift appeared in both arms, which preserved the estimated comparative effect. This pattern highlights a methodological distinction between relative and absolute measures: a framework can capture the treatment contrast with high fidelity even when baseline risk is not perfectly calibrated, consistent with prior evidence that relative effects are more stable and transportable across populations than absolute estimates (Deeks, 2002; Engels et al., 2000; Lesko et al., 2018). The simulated docetaxel-arm results are also in line with those of contemporary randomized trials in this setting. Median OS in the docetaxel arms of CONTACT-01^14^, EVOKE-01^13^ and TROPION-Lung01^15^ ranged from 9.8 to 11.8 months, and median PFS from 3.7 to 4.0 months, compared with simulated medians of 10.7 months (OS) and 3.8 months (PFS) and observed LATIFY medians of 10.0 and 4.1 months. This supports the plausibility of the baseline risk estimates even where small differences in absolute medians remain.

For progression-free survival, the framework again predicted a null result. The prospectively simulated medians were close to the observed values (3.8 versus 4.1 months for docetaxel and 4.0 versus 4.1 months for the combination), but the summary hazard ratios differed by 0.20 and lay on opposite sides of the null (1.07 simulated versus 0.87 observed). The prospectively generated curves help explain why. They overlapped closely throughout follow-up, with slightly higher survival in the combination arm during the first 8–9 months and slightly lower survival thereafter. When the hazard ratio changes over time in this way, a summary based on survival at the end of follow-up, which reflects the cumulative effect, can diverge from a Cox estimate, which weights the entire follow-up period. To test this, we conducted a post hoc Monte Carlo analysis that applied standard Cox regression to the same patient-level predicted PFS probabilities while reproducing the trial’s enrollment and censoring dynamics (297 patients per arm, 32 patients enrolled per month, 5% loss to follow-up per year, and progression assessed at intervals of about 2 months). Across 5,000 simulated trials, the mean hazard ratio was 0.95 (95% interval 0.77– 1.16). This estimate lies on the same side of the null as the observed 0.87 (95% CI 0.73– 1.04), reduces the gap from 0.20 to 0.08, and falls within the observed confidence interval. Median PFS in the Monte Carlo analysis was higher (5.0 months for the combination and 4.6 months for docetaxel) than in the prospective simulation and in the trial (4.1 months in both arms). This is expected, because imposing a scheduled assessment interval, with some variability, on the detection of progression records events at the next assessment and not when they occur. The difference between arms remained small in both analyses. As noted in the methods section, because progression is not captured in structured real-world data, PFS was derived from predicted OS through a prespecified proxy. Since the trial-level association between PFS and OS treatment effects in immunotherapy-treated NSCLC is moderate,^29^ we interpret PFS as supportive evidence and OS as the primary evidence.

These findings underscore the value of evaluating simulation performance along several complementary dimensions, including binary trial success, relative effect, arm-level medians and the shape of the survival curves, instead of relying on a single metric.

## Informativeness of the prediction

The prediction was made in a setting of equipoise. The combination had looked favourable in the non-randomized HUDSON module,^16,17^ so the simulation ran against the phase II signal that supported the phase III trial. The model estimated an effect size and not only a direction, in a setting where contemporary randomized trials of novel agents against docetaxel after immunotherapy and chemotherapy have not shown a significant overall survival benefit^12–15^. A null PFS prediction was not a foregone conclusion either: CONTACT-01 and TROPION-Lung01 each significantly improved PFS (HR 0.74 and 0.75, respectively) without improving OS^14,15^.

## Implications for oncology drug development

Late-stage failure is particularly costly in oncology, where about 3-7% of drugs entering phase 1 are ultimately approved^1,2^ and a large share of negative phase 3 trials proceed without strong supporting phase 2 evidence^3^. The LATIFY simulation illustrates how a prospective estimate can add an independent quantitative view at the moment a program moves from a promising non-randomized signal into a large, randomized trial. Such a simulation could inform go/no-go decisions by providing quantitative expectations regarding the likelihood of observing a clinically meaningful effect, and by testing the planned trial’s assumptions about comparator survival, effect size and power.

Beyond binary decisions, prospective simulation may help support trial design, including evaluating the influence of eligibility criteria and line of therapy on treatment effect, estimating sample size and follow-up, comparing endpoint strategies, and weighing alternative development paths such as a different combination or an earlier disease setting. Because the costs of an error are asymmetric, decisions should consider sensitivity as well as specificity, we therefore view simulation as a complement to clinical, translational and statistical review and not as an autonomous decision rule, consistent with the risk-based, context-of-use approach of ICH M15^32^.

## Limitations and future directions

Several limitations should be considered when interpreting these findings. At the same time, many of them represent active areas of methodological development.

First, this is one prospective phase III prediction. Although supported by patient-level and trial-level validation, additional pre-registered predictions across positive and negative oncology trials are needed to characterize performance across a wider range of effect sizes and settings.

Second, the approach depends on the quality and representativeness of real-world data, which may differ from trial populations. The simulated cohort was older and included more women than the trial population (median age 68.4 versus 64.7 years; 42.3% versus 27.2% female), and such differences may impact the expected base event rates as well as the predicted treatment effect.

Third, progression is not reliably captured in structured real-world data. PFS therefore relied on a proxy derived from predicted OS and should not be read as a validated prediction of RECIST-defined progression. Future work could model radiographic assessment schedules and progression definitions explicitly.

Finally, treatment effects were derived from simulated survival probabilities at a prespecified 18-month horizon and not from a Cox model. The method approximated the Cox hazard ratio well in the validation trials, but it can diverge when the hazard ratio changes over time, as seen in the PFS comparison, where nearly overlapping curves changed relative position late in follow-up. A Monte-Carlo simulation approach was implemented post hoc, showing better concordance of the hazard ratio and may be considered in future prospective simulations.

Taken together, the results of this study support the potential of real-world data–driven, biologically informed simulation as a decision-support tool for oncology development, capable of generating prospective insights to inform trial design, portfolio strategy and evidence generation, while preserving the randomized trial as the definitive test of efficacy.

## ACKNOWLEDGEMENTS

Large language models (Claude by Anthropic and ChatGPT by OpenAI) were used as assistive tools for manuscript preparation. Figures presenting study results were generated directly from the underlying data using python and do not represent generative-model approximations. All analyses, figures, and manuscript content were reviewed, edited, and verified by the authors, who take full responsibility for the final manuscript.

## DATA AVAILABILITY STATEMENT

The patient-level claims and electronic health record data used in this study were obtained under license from PurpleLab and OMNY Health and cannot be shared publicly owing to contractual and privacy restrictions; access may be requested from the respective data providers. The biomedical knowledge graph and the ClinBoost modeling framework are proprietary to QuantHealth Ltd. The prespecified, time-stamped simulation outputs for VESALIUS-CV deposited before trial readout are publicly available on the Open Science Framework at https://osf.io/ve9wx/overview. Aggregate simulation results supporting the findings of this study are provided in the article and its Supplementary Material

## Supplementary Appendix

**Supplementary Table S1:**
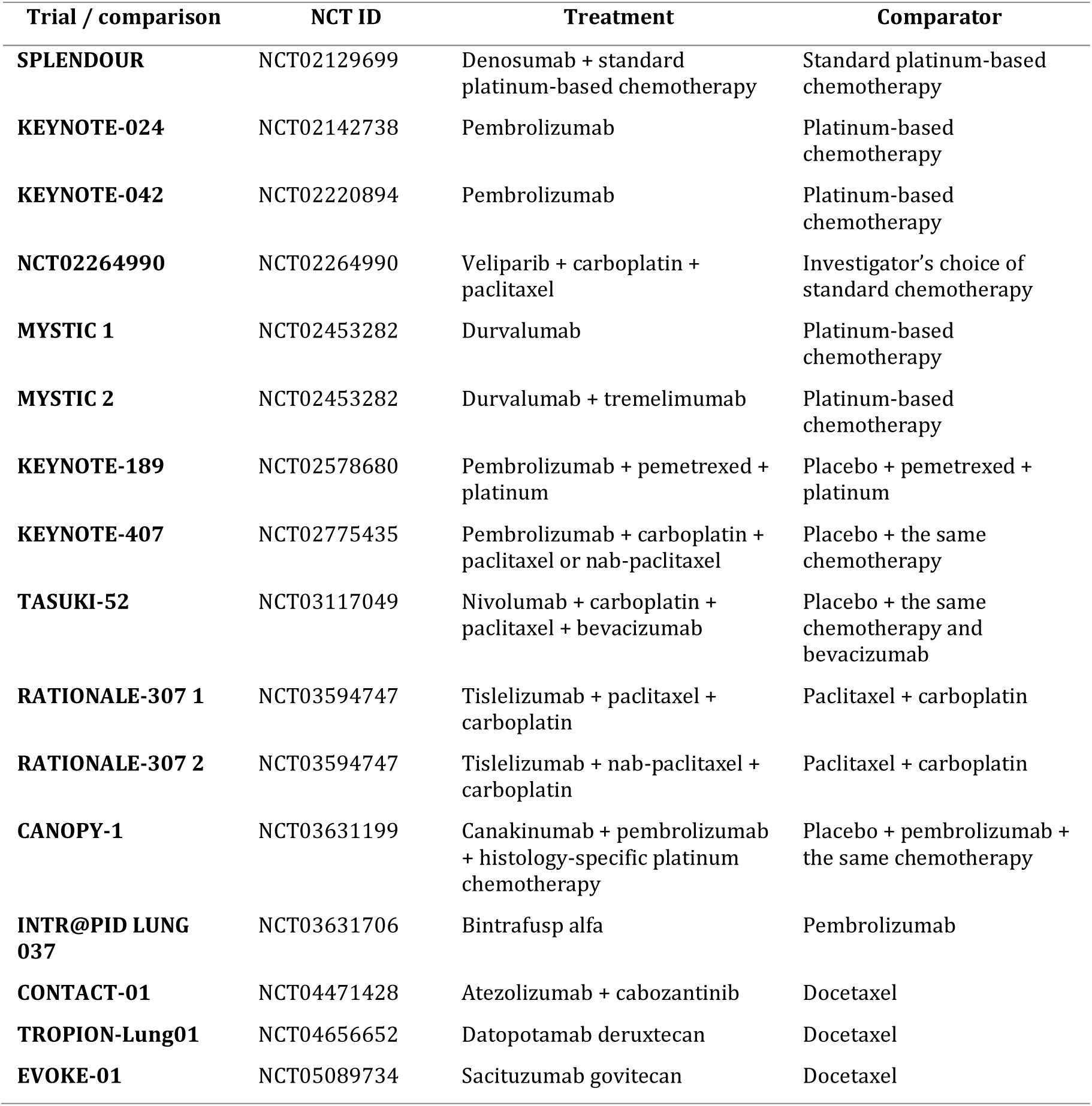
Clinical trials used for model validation.

### Supplementary Methods S1. Transformation of predicted OS trajectories to a PFS proxy

Progression is not captured in the structured real-world data to train the model directly on trial-defined PFS. We therefore used model predicted patient-level OS survival predictions to construct a progression-related proxy for trial simulation. The transformation was designed to align the level of the simulated curve with published PFS results while retaining differences between simulated patients and treatment arms.

The transformation was developed using historical trial data. The model, published PFS reference curve, transformation parameters, and analysis time point were fixed before the LATIFY trial results became available. No observed PFS or OS outcomes from the LATIFY were used to construct or adjust its prediction.

Let S_OS,a(t) denote the simulated OS survival probability for prospective trial arm a at time t. Let mean_S_OS,ref(t) denote the mean simulated OS probability in the historical reference data, and PFS_ref(t) the corresponding published PFS reference probability. The prespecified transformation was:

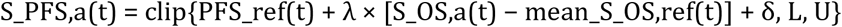

Here, λ is a positive multiplier, δ is a fixed offset, and clip{x, L, U} restricts the result to the specified probability bounds.

The same transformation was applied to both prospective trial arms. At the prespecified analysis time, transformed arm probabilities were converted to cumulative hazards using H_a(t) = −ln[S_PFS,a(t)], and the treatment-to-control ratio was used as an approximation to the PFS hazard ratio. These outputs are prospective predictions from an OS-derived PFS proxy, rather than predictions of directly observed radiographic progression.

### Supplementary Methods S2. Statistical methods for prospective simulation of survival outcomes

#### S2.1 Prospective simulation average probability framework

The simulation framework outputs, for each virtual patient, a survival probability at each discrete time point, not an observed event or censoring time. Standard trial analyses that require individual event times, namely Kaplan–Meier estimation from event data, the log-rank test and Cox regression, therefore could not be applied directly. Arm-level estimates were instead derived from the simulated survival probabilities, using a prespecified procedure that mirrors the quantities reported in randomized trials: a survival curve, a median survival time, and a hazard ratio with its confidence interval and p-value.

#### S2.2 Survival curves and their uncertainty

The arm-level survival curve is the mean of the patient-level survival probabilities at each time point. Because this mean is a proportion, uncertainty was expressed with Agresti–Coull confidence limits, treating the curve as a binomial proportion evaluated at the assumed trial sample size per arm (297). The width of the resulting intervals therefore reflects the sample size assumed for the simulated trial and not variability in the underlying real-world cohort. The curves are displayed in Kaplan–Meier format with no censoring.

#### S2.3 Median survival

Median survival was defined as the earliest time at which the linearly interpolated mean survival curve reaches 50%. Its confidence interval was obtained by applying the same procedure to the lower and upper confidence curves, whose crossing times with 50% give the upper and lower bounds of the interval. This avoids resampling and keeps the interval consistent with the pointwise uncertainty of the curve.

#### S2.4 Hazard ratio

Under a proportional-hazards model, the ratio of cumulative hazards between arms equals the hazard ratio, and the cumulative hazard at time t is the negative logarithm of survival at t. The hazard ratio was therefore estimated as the ratio of log survival in the investigational arm to that in the comparator arm at the end of follow-up (Perneger, T. V. (2008). Contemporary clinical trials, 29(5), 762-766; Moodie, P. F., Nelson, N. A., & Koch, G. G. (2004). Statistics in Medicine, 23(7), 1075-1093). Its 95% confidence interval and two-sided p-value were derived on the log scale using the delta method, propagating the Agresti–Coull variance of each arm’s survival estimate through the log transformations and testing the log hazard ratio against zero with a normal approximation.

#### S2.5 Relation to the Cox hazard ratio

This estimator evaluates the treatment contrast at a single horizon, so it summarizes the cumulative effect over the whole follow-up period, whereas the Cox model weights follow-up by the number of patients at risk at each event time. The two estimates coincide when hazards are proportional and can diverge when the hazard ratio changes over time, for example when nearly overlapping curves slightly cross late in follow-up. Across the validation trials, simulation results based on this estimate were well correlated and approximated published Cox hazard ratios (see results “Summary of model validation”), but it should be read as an approximation and not as a Cox estimate.

### Supplementary Methods S3. Post hoc Monte Carlo simulation of trial outcomes

#### S3.1 Monte Carlo simulation framework

After the LATIFY results were published, we ran a post hoc Monte Carlo analysis to evaluate the sensitivity of the prospective PFS hazard ratio to the estimation method. The prospective framework outputs patient-level survival probabilities, not event times, and its hazard ratio is approximated as the ratio of cumulative hazards (negative log survival) at an 18-month horizon (Supplementary Methods S1). When the treatment effect varies over follow-up, this fixed-horizon summary can differ from the Cox estimate, which weights the hazard across the whole follow-up. Generating event times from the same predicted curves allows a Cox model to be applied. The prospective estimates in the main analysis are unchanged and were generated under the predefined plan.

#### S3.2 Generating virtual trials

In each realisation, 297 patients per arm (594 in total, matching LATIFY enrolment) were sampled from the eligible virtual population with replacement and allocated 1:1. For each patient, an event time was generated by inverse-transform sampling from the treatment-specific survival curve. The curve was linearly interpolated to daily resolution, and the event time was the first time it fell below a uniform random draw. Patients whose curve did not fall below the draw within the horizon had no event.

#### S3.3 Trial-conduct features

- *Enrolment:* Each patient’s enrolment time was drawn uniformly across the accrual window at a rate of ∼32 patients per month (about 18.6 months for 594 patients).
- *Loss to follow-up:* 5% per year, uniform pattern.
- *Assessment:* progression is detected only at scheduled visits every 2 months, with random variation in visit timing of up to ±30% of the interval around each scheduled date, to reflect that patients do not attend imaging exactly on schedule. The observed time is the latent time rounded up to the next visit, so detection is always delayed.
- *Administrative censoring:* follow-up ends at the analysis cutoff set to 18 months of followup to mirror the prospective simulation.

#### S3.4 Analysis of each realisation

Each simulated trial was analysed with conventional methods. These were Kaplan–Meier curves and median PFS, a Cox proportional hazards model for the HR and its confidence interval, and the log-rank test for significance.

#### S3.5 Summarising across realisations

We ran 5,000 realisations. The summary reported the mean HR with its 2.5th–97.5th percentile simulation interval. The percentile interval describes variation across virtual trials from patient sampling and trial conduct. It is not a confidence interval from a single trial and excludes uncertainty in the underlying predictions.

#### S3.6 Interpretation

Because the analysis was designed after the observed result was known, it tests sensitivity of the conclusion to method. It is not independent evidence of predictive accuracy. Imposing a 2-month assessment interval delays detected progression and raises the medians relative to the prospective simulation (5.0 and 4.6 months versus 3.8 and 4.0). The LATIFY imaging schedule was not available to us, so the interval is an assumption.

